# Implementation of a virtual delivery model for rapid genomic sequencing in safety-net NICUs

**DOI:** 10.64898/2026.12.05.26369739

**Authors:** Alissa M. D’Gama, Sonia Hills, Jessica Douglas, Monica H. Wojcik, Casie Genetti, Meghan Werner, Stefan M. Leonard, Vanessa Young, Klaus Schmitz-Abe, Timothy W. Yu, Pankaj B. Agrawal, Margaret G. Parker, the VIGOR Network

## Abstract

**Objectives:** To examine implementation of a virtual delivery model for rapid genomic sequencing in safety-net NICUs. We hypothesized that our model would have high penetration (percentage of eligible infants who completed the rapid genomic sequencing process through disclosure) across participating safety-net NICUs.

**Methods:** We conducted an implementation study across 9 safety-net NICUs (>40% Hispanic or Non-Hispanic Black patients) lacking routine access to rapid genomic sequencing. Local neonatologists identified infants from English or Spanish-speaking families with suspected genetic disorders and referred interested parents to a study team at a pediatric referral center who enrolled infants and parents. Rapid genomic sequencing was performed at a clinically accredited vendor, the vendor provided reports within 5-14 days, and the study team created customized “Clinical Interpretive Reports” to help site neonatologists disclose results to families. We examined the penetration, equity of penetration, timeliness, diagnostic yield, and clinical utility of our model.

**Results:** 225/315 eligible infants (71.4%) completed the rapid genomic sequencing process (228 enrolled, 226 sequenced, and 225 had a disclosure); this rate did not differ by maternal race/ethnicity, maternal language, or site. Median time from referral to disclosure was 23 days (IQR 17-30), diagnostic yield was 30.5% (69/226), and clinical utility was reported for 95/226 infants (42%) based on Clinical Interpretive Report recommendations and 89/193 (46.1%) based on site neonatologist surveys.

**Conclusions:** Through our virtual delivery model, >70% of infants with suspected genetic conditions in safety-net NICUs completed the rapid genomic sequencing process. Expansion of such models may facilitate equitable access to genomic care.

**What’s Known on This Subject:** Rapid genomic sequencing has high diagnostic and clinical utility for critically ill infants with suspected genetic conditions. However, access has been largely limited to referral centers and often unavailable in safety-net NICUs disproportionately serving racially/ethnically minoritized populations.

**What This Study Adds:** Through our virtual delivery model, >70% of infants with suspected genetic conditions in safety-net NICUs received rapid genomic sequencing in a timely manner, with high diagnostic and clinical utility. Expansion of such models may facilitate equitable access to genomic care.

## Introduction

Many genetic disorders present in the neonatal period and are associated with significant morbidity and mortality.^1–4^ Rapid genomic sequencing (rGS) has high diagnostic, clinical, and personal utility for critically ill infants with suspected genetic disorders admitted to Neonatal Intensive Care Units (NICUs) and their families, enabling earlier precision genetic diagnosis, informing precision management, and ultimately improving outcomes.^5–31^ Despite demonstrated utility, access to rGS has been largely limited to NICUs in large referral centers in the US ^32–35^ and often unavailable in safety-net NICUs disproportionately serving low-income and racially/ethnically minoritized populations, creating a health equity gap that contributes to social disparities in neonatal care.^33, 36–42^ Multiple barriers limit the availability of rGS for critically ill infants with suspected genetic disorders cared for in safety-net settings. Actual and/or perceived barriers cited in prior studies as well as our pre-implementation focus groups with safety-net NICU providers included cost, ordering logistics, and lack of genetics expertise for patient selection, consent, results interpretation, disclosure, and follow-up.^34, 35, 43–48^

To address these barriers contributing to the research-practice gap for rGS in safety-net NICU settings, we performed a proof-of-concept implementation science study, the VIrtual GenOme centeR for infant health (VIGOR) study.^49^ We developed and implemented an innovative virtual delivery model for genomic care, in which rGS at safety-net NICUs was supported by a virtual genome center based at a pediatric referral center.^36^ Our overall goal was to examine implementation outcomes that may be used to inform decision-making about broader dissemination of virtual genomic care delivery models in US NICUs. Our primary outcome was the penetration of our model, defined as the proportion of eligible infants and their caregivers who completed the rGS process. Our secondary outcomes included equity of penetration, timeliness, diagnostic yield, and clinical utility.

## Methods

### Study Design and Oversight

The overall VIGOR study design and protocol have been described previously.^36^ VIGOR was a multicenter implementation study based out of Boston Children’s Hospital (BCH) with nine participating safety-net NICU sites (Supplementary Methods), defined as serving >40% Non-Hispanic Black or Hispanic patients.^50^ Participating NICUs were required to be level 3 or 4 with a minimum 20 beds and 250 admissions per year and lack routine access to rGS at the time of recruitment. The study was approved by the BCH Institutional Review Board (IRB) as the single IRB with active reliance agreements at participating sites. Electronic consent was obtained for participating infants (from parents) and parents. Consent was implied by completion of study procedures for participating neonatologists.

### Participants

We included infants from English or Spanish-speaking families who were admitted to participating NICUs and suspected to have a genetic condition. We excluded infants who had prior genetic diagnoses, clinical features pathognomonic for a known chromosomal abnormality, congenital anomalies known to have low genetic diagnostic yield (e.g., isolated gastroschisis), a presentation likely due to environmental or other non-genetic causes, or a known family history of a genetic disease that matched the infant’s clinical features. Logistical eligibility criteria are detailed in the Supplementary Methods. Biological parents of participating infants were eligible to provide samples for rGS and participate in surveys; other primary caregivers were eligible to participate in surveys. Neonatologists at participating NICUs were eligible to participate in study procedures after viewing an orientation module about the study and completing an attestation form.

### Rapid GS Process

Our virtual delivery model for rGS included the following steps: (1) Neonatal clinicians were provided with genomic medicine education (see Supplementary Methods) and identified eligible infants. 2) Neonatal providers approached the parents of eligible infants to determine interest and referred interested parents to the BCH VIGOR team for virtual consent. (3) Parents provided electronically signed consent and could opt in or out of receiving American College of Medical Genetics and Genomics (ACMG) secondary findings.^51^ (4) Blood or buccal samples were collected from infants by the participating sites and buccal samples were collected from up to two biological parents using vendor kits. Study teams at the participating sites placed the rGS orders in the vendor portal. Rapid GS (we transitioned from exome to genome sequencing during the study period) was performed by a Clinical Laboratory Amendment (CLIA) certified vendor (GeneDx; Gaithersburg, MD).^52^ (5) The vendor provided a written report to the participating sites and BCH VIGOR team within 5-14 days of receiving samples. The vendor reported results for the clinical indication as Positive, Negative, or Other (e.g., Possibly Associated with Reported Phenotype) and classified reported variants using standardized ACMG criteria.^53^ (6) The BCH VIGOR team then created customized Clinical Interpretive Reports (CIRs) with additional interpretative and management guidance that were sent to participating sites within 3 business days. The team created 5 customizable CIR templates: Diagnostic, Likely of Clinical Relevance, Indeterminate Clinical Relevance, Less Likely of Clinical Relevance, and Non-Diagnostic, which have been described in detail previously.^54^ (7) Neonatologists at participating sites disclosed results to parents. They had the option to discuss results with the BCH VIGOR team before or after the disclosure and/or include other site providers in the disclosure as available or desired. Per IRB requirements, a BCH VIGOR team member was present during the disclosure but did not participate except to correct clear errors (occurred <5 times).

### Data Collection

Sites abstracted data from the electronic medical record and filled out a monthly site log with each screened infant, a referral form for each referred infant, and a medical history form at enrollment and NICU discharge for each enrolled infant. The BCH VIGOR team abstracted data from the vendor rGS reports and CIRs. Parents completed a survey at enrollment and neonatologists completed a survey after each disclosure. Missing data was categorized as “Unknown”. All abstracted data was stored in a BCH-hosted Research Electronic Data Capture (REDCap) database.^55^ Please see further details in Supplementary Methods.

### Outcomes

Our implementation science outcomes included implementation and service outcomes informed by the Proctor Implementation Framework.^56^ The primary outcome was the implementation outcome of penetration of the rGS process, defined as the percentage of eligible infants who were enrolled, had rGS sent, had a vendor report delivered, had a CIR delivered, and had a family disclosure session. Secondary outcomes were the service outcomes of equity of penetration, timeliness of the rGS process, and effectiveness of the rGS process examined as diagnostic yield and clinical utility. Equity of penetration was defined as the difference in penetration according to maternal race/ethnicity, maternal language, and study site. For timeliness, we calculated the time in days between each study step (referral, enrollment, rGS start, vendor report, CIR, and disclosure) and the overall turnaround time, defined as the time in days from referral to disclosure. Diagnostic yield was defined as the percentage of infants who received rGS who had diagnostic findings, defined as findings triaged to Diagnostic or Likely of Clinical Relevance CIR types. We examined VIGOR-perceived clinical utility based on recommendations made in the CIR and provider-perceived clinical utility based on the provider post-disclosure surveys (for providers who answered questions about next steps in clinical care after the disclosure including based on information in the CIR if viewed). We used the following categories for clinical utility: treatment, workup, referral to or continued follow up with subspecialists, goals of care, monitoring, and family member evaluation. We also abstracted patient/family resources and research opportunities.

### Statistical Analysis

We utilized descriptive summary statistics to analyze cohort demographic and clinical features, rGS features, penetration, diagnostic yield, and clinical utility. We analyzed equity of penetration using chi-square tests and timeliness by site using Kruskal-Wallis test. We analyzed associations of clinical, demographic, and rGS features with genetic diagnosis status using chi-square and Mann-Whitney U tests. Analysis was performed using Microsoft Excel (Version 16.91), SPSS (Version 29.0.2.0), and RStudio (Version 2024.12.0+467) with statistical significance set at p<0.05.

## Results

Between October 2022 and December 2025, 484 infants across the 9 participating safety-net NICU sites were screened, of which 315 infants were determined to be eligible for enrollment. Parents of 228 eligible infants consented to their infant participating in the study; 2 infants subsequently became ineligible prior to receiving rGS. Of the 226 infants who received rGS, 1 entered state custody before a family disclosure session could occur. The overall penetration of the VIGOR model was 71.4% (225/315) (**Figure 1**). Penetration did not differ by site, maternal race/ethnicity, or maternal language (**Table 1**).

**Figure 1:**
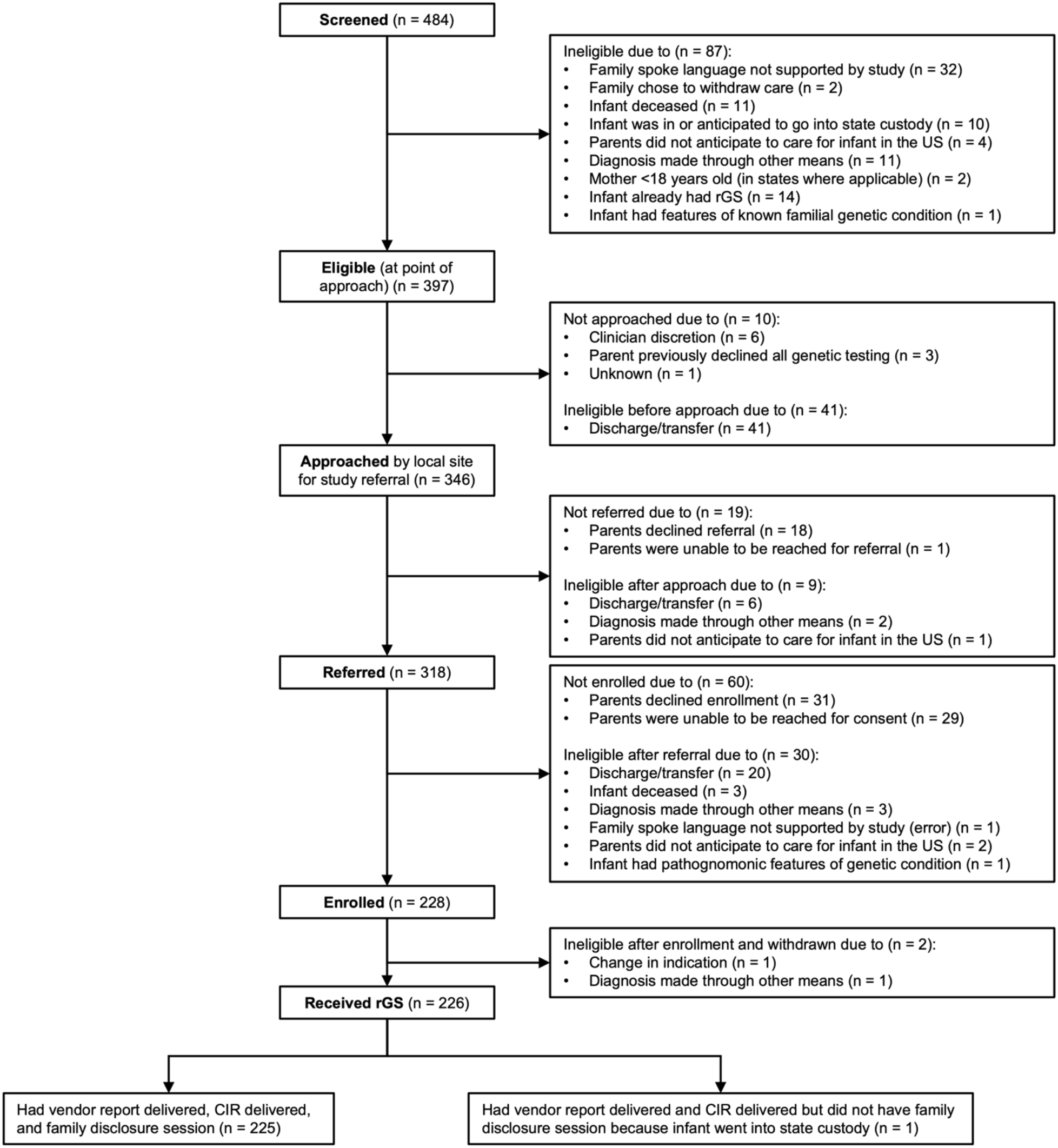
Study Workflow. rGS, rapid genomic sequencing; CIR Clinical Interpretive Report.

**Table 1:** Equity of penetration.

|  | **Total (n=315)** | **Eligible and completed VIGOR process (n=225)<sup>a</sup>** | **Eligible and did not complete VIGOR process (n=90)** | **p value** |
|---|---|---|---|---|
| Maternal race/ethnicity; N (%) |  |  |  |  |
| Asian | 6 (1.9) | 5 (2.2) | 1 (1) | 0.45 |
| Black/African-American | 62 (19.7) | 41 (18.2) | 21 (23) |  |
| Hispanic any race | 125 (39.7) | 84 (37.3) | 41 (46) |  |
| White | 101 (32.1) | 80 (35.6) | 21 (23) |  |
| Multiple | 3 (1.0) | 2 (0.9) | 1 (1) |  |
| Other<sup>b</sup> | 1 (0.3) | 1 (0.4) | 0 (0) |  |
| Unknown | 17 (5.4) | 12 (5.3) | 5 (6) |  |
| Maternal language; N (%) |  |  |  |  |
| English | 246 (78.1) | 176 (78.2) | 70 (78) | 0.93 |
| Spanish | 69 (21.9) | 49 (21.8) | 20 (22) |  |
| Site; N (%) |  |  |  |  |
| Baystate | 36 (11.4) | 28 (12.4) | 8 (9) | 0.27 |
| Boston Medical Center | 10 (3.2) | 5 (2.2) | 5 (6) |  |
| Cooper | 53 (16.8) | 38 (16.9) | 15 (17) |  |
| Driscoll/DHR | 20 (6.3) | 16 (7.1) | 4 (4) |  |
| Galveston | 26 (8.3) | 21 (9.3) | 5 (6) |  |
| Miami | 84 (26.7) | 58 (25.8) | 26 (29) |  |
| Tenet | 10 (3.2) | 4 (1.8) | 6 (7) |  |
| UMass | 44 (14.0) | 32 (14.2) | 12 (13) |  |
| USA | 32 (10.2) | 23 (10.2) | 9 (10) |  |

VIGOR, Virtual Genome Center; DHR: Doctors Hospital at Renaissance; UMass: University of Massachusetts; USA: University of South Alabama.
Percentages may not add to 100% due to rounding.
<sup>a</sup> Includes 2 sets of twins and 1 set of non-twin siblings
<sup>b</sup> Race not specified beyond other

Baseline data for the 226 infants who received rGS and their enrolled caregivers is summarized in **Table 2** and **Supplementary Table 1**. The median age at enrollment was 19 days (interquartile range [IQR] 9-39) and the most common referral indication was one or more congenital anomalies (157/226 infants, 69.5%). During the study period, 44/226 infants (19.5%) received exome sequencing and 182/226 (80.5%) received genome sequencing. Sequencing was most commonly performed as a trio with the infant and both biological parents (170/226, 75.2%). The overall turnaround time from referral to disclosure was a median of 23 days (IQR 17-30), which significantly differed by site (p=0.001) (**Table 3**). At the time of disclosure to the family, 113/226 infants (50.0%) had been discharged from the enrolling NICU.

**Table 2:** Demographic and clinical characteristics of infants who received rGS.

|  | **Total<br>(n = 226)<sup>a</sup>** | **Diagnostic<br>(n = 69)** | **Non-diagnostic<br>(n = 157)** | **p value** |
|---|---|---|---|---|
| Site; N (%) |  |  |  |  |
| Baystate | 28 (12.4) | 12 (17) | 16 (10.2) | 0.71 |
| Boston Medical Center | 5 (2) | 1 (1) | 4 (2.5) |  |
| Cooper | 38 (16.8) | 10 (15) | 28 (17.8) |  |
| Driscoll/DHR | 16 (7.1) | 4 (6) | 12 (7.6) |  |
| Galveston | 21 (9.3) | 4 (6) | 17 (10.8) |  |
| Miami | 58 (25.7) | 17 (25) | 41 (26.1) |  |
| Tenet | 4 (1.8) | 2 (3) | 2 (1.3) |  |
| UMass | 33 (14.6) | 12 (17) | 21 (13.4) |  |
| USA | 23 (10.2) | 7 (10) | 16 (10.2) |  |
| Sex assigned at birth; N (%) |  |  |  |  |
| Female | 101 (44.7) | 36 (52) | 65 (41.4) | 0.28 |
| Male | 124 (54.9) | 33 (48) | 91 (58.0) |  |
| Undetermined | 1 (0.4) | 0 (0) | 1 (0.6) |  |
| Parent-reported race/ethnicity; N (%) |  |  |  |  |
| American Indian/Alaskan Native | 1 (0.4) | 0 (0) | 1 0.6) | 0.11 |
| Asian | 3 (1.3) | 1 (1) | 2 (1.3) |  |
| Black/African-American | 20 (8.8)<sup>b</sup> | 7 (10) | 13<sup>b</sup> (8.3) |  |
| Hispanic any race | 66 (29.2) | 14 (20) | 52 (33.1) |  |
| White | 53 (23.5)<sup>c,d</sup> | 17<sup>b,d</sup> (25) | 36<sup>b</sup> (22.9) |  |
| Multiple | 17 (7.5)<sup>b</sup> | 8 (12) | 9<sup>b</sup> (5.7) |  |
| Other<sup>e</sup> | 3 (1.3)<sup>b</sup> | 3<sup>b</sup> (4) | 0 (0) |  |
| Decline to answer | 7 (3.1)<sup>b,f</sup> | 3<sup>e</sup> (4) | 4<sup>b</sup> (2.5) |  |
| Unknown | 56 (24.8) | 16 (23) | 40 (25.5) |  |
| Gestational age; N (%) |  |  |  |  |
| ≥37 weeks | 99 (43.8) | 43 (62) | 56 (35.7) | <0.001 |
| <37 weeks | 127 (56.2) | 26 (38) | 101 (64.3) |  |
| Birth weight; N (%) |  |  |  |  |
| ≥2500 g | 99 (43.8) | 32 (46) | 67 (42.7) | 0.61 |
| <2500 g | 127 (56.2) | 37 (54) | 90 (57.3) |  |
| Age at enrollment (days, median [IQR]) | 19<br>(9-39) | 13<br>(6-35) | 21<br>(12–40) | 0.009 |
| Site rGS indication<sup>g</sup>; N (%) |  |  |  |  |
| One or more congenital anomalies | 157 (69.5) | 49 (71) | 108 (68.8) | 0.74 |
| Dysmorphic features | 68 (30.1) | 32 (46) | 36 (22.9) | <0.001 |
| Neurologic symptoms (seizures, hypotonia, etc.) | 45 (19.9) | 20 (29) | 25 (15.9) | 0.02 |
| Suspected metabolic disease | 12 (5.3) | 4 (6) | 8 (5.1) | 0.83 |
| Growth/feeding issues<br>(IUGR/SGA, FTT, etc.) | 71 (31.4) | 22 (32) | 49 (31.2) | 0.92 |
| Other suspected Mendelian condition | 90 (39.8) | 23 (33) | 67 (42.7) | 0.19 |
| Family history of a genetic disorder (without known molecular genetic diagnosis in family members) | 9 (4) | 5 (7) | 4 (2.5) | 0.10 |
| Type of rGS; N (%) |  |  |  |  |
| Exome sequencing | 44 (19.5) | 17 (25) | 27 (17.2) | 0.19 |
| Genome sequencing | 182 (80.5) | 52 (75) | 130 (82.8) |  |
| Family structure for rGS; N (%) |  |  |  |  |
| Proband | 5 (2.2) | 2 (3) | 3 (1.9) | 0.82 |
| Duo | 46 (20.4) | 15 (22) | 31 (19.7) |  |
| Trio | 170 (75.2) | 50 (73) | 120 (76.4) |  |
| Quad | 1 (0.4) | 0 (0) | 1 (0.6) |  |
| Atypical trio<sup>h</sup> | 4 (1.8) | 2 (3) | 2 (1.3) |  |
| Admitted to enrolling NICU at time of rGS vendor report; N (%) | 135 (59.7) | 46 (66) | 89 (56.7) | 0.16 |
| Admitted to enrolling NICU at time of rGS result disclosure; N (%) | 113<sup>i</sup> (50.0) | 41 (59) | 72<sup>i</sup> (45.9) | 0.06 |
| Disposition from NICU admission; N (%) |  |  |  |  |
| Home | 173 (76.5) | 54 (78) | 119 (75.8) | 0.66 |
| Transferred | 33 (14.6) | 8 (12) | 25 (15.9) |  |
| Deceased | 20 (8.8) | 7 (10) | 13 (8.3) |  |

rGS, rapid genomic sequencing; DHR: Doctors Hospital at Renaissance; UMass: University of Massachusetts; USA: University of South Alabama; IQR, interquartile range; IUGR, intrauterine growth restriction; SGA, small for gestational age; FTT, failure to thrive; NICU, neonatal intensive care unit.
Percentages may not add to 100% due to rounding.
<sup>a</sup> Includes two sets of twins and one set of non-twin siblings
<sup>b</sup> Includes one infant with unknown ethnicity
<sup>c</sup> Includes two infants with unknown ethnicity
<sup>d</sup> Includes one infant with prefer not to answer ethnicity
<sup>e</sup> Individual racial categories not specified beyond other
<sup>f</sup> Includes one infant of non-Hispanic ethnicity
<sup>g</sup> Infants could have more than one indication
<sup>h</sup> Atypical trios consisted of infant, infant’s affected twin, and biological mother
<sup>i</sup> Does not include one infant who did not have a disclosure

**Table 3:**
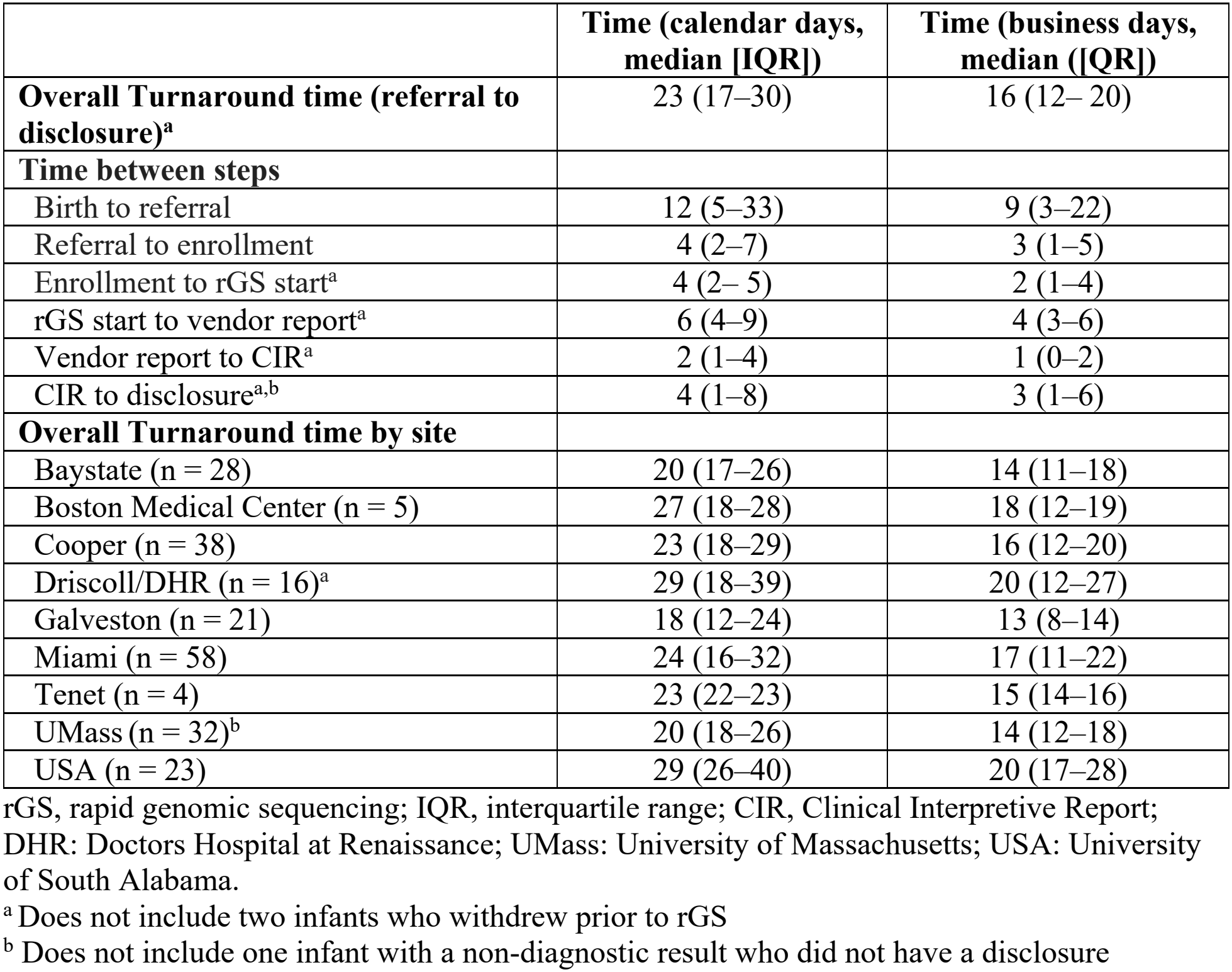
Timing of rGS process.

|  | **Time (calendar days, median [IQR])** | **Time (business days, median ([QR])** |
|---|---|---|
| **Overall Turnaround time (referral to disclosure)<sup>a</sup>** | 23 (17–30) | 16 (12– 20) |
| **Time between steps** |  |  |
| Birth to referral | 12 (5–33) | 9 (3–22) |
| Referral to enrollment | 4 (2–7) | 3 (1–5) |
| Enrollment to rGS start<sup>a</sup> | 4 (2– 5) | 2 (1–4) |
| rGS start to vendor report<sup>a</sup> | 6 (4–9) | 4 (3–6) |
| Vendor report to CIR<sup>a</sup> | 2 (1–4) | 1 (0–2) |
| CIR to disclosure<sup>a,b</sup> | 4 (1–8) | 3 (1–6) |
| **Overall Turnaround time by site** |  |  |
| Baystate (n = 28) | 20 (17–26) | 14 (11–18) |
| Boston Medical Center (n = 5) | 27 (18–28) | 18 (12–19) |
| Cooper (n = 38) | 23 (18–29) | 16 (12–20) |
| Driscoll/DHR (n = 16)<sup>a</sup> | 29 (18–39) | 20 (12–27) |
| Galveston (n = 21) | 18 (12–24) | 13 (8–14) |
| Miami (n = 58) | 24 (16–32) | 17 (11–22) |
| Tenet (n = 4) | 23 (22–23) | 15 (14–16) |
| UMass (n = 32)<sup>b</sup> | 20 (18–26) | 14 (12–18) |
| USA (n = 23) | 29 (26–40) | 20 (17–28) |

rGS, rapid genomic sequencing; IQR, interquartile range; CIR, Clinical Interpretive Report; DHR: Doctors Hospital at Renaissance; UMass: University of Massachusetts; USA: University of South Alabama.
<sup>a</sup> Does not include two infants who withdrew prior to rGS
<sup>b</sup> Does not include one infant with a non-diagnostic result who did not have a disclosure

Based on the clinical indication, the vendor reported rGS results as Positive for 52/226 infants (23.0%), Negative for 90/226 (39.8%), and Other (e.g., possibly associated with reported phenotype) for 84/226 (37.2%). The VIGOR team triaged the CIRs to Diagnostic for 50/226 infants (22.1%; 3 considered partial diagnoses), Likely of Clinical Relevance for 18/226 (8.0%; 2 considered partial diagnoses), Indeterminate Clinical Relevance for 24/226 (10.6%), Less Likely of Clinical Relevance for 21/226 (9.3%), and Non-Diagnostic for 113/226 (50.0%); one CIR was updated from Non-Diagnostic to Likely of Clinical Relevance based on subsequent mitochondrial sequencing results (considered a partial diagnosis) (**Figure 2A**). Our overall diagnostic yield was 69/226 (30.5%); this did not differ significantly between sites. Infants with diagnostic findings were younger at enrollment than infants with non-diagnostic findings (median 13 days versus 21 days; p=0.009). Diagnostic yield was higher for term versus preterm infants (43/99 [43%] versus 26/127 [20.5%]; p<0.001), for infants with versus without dysmorphic features (32/68 [47]%) versus 37/158 [23.4%]); p<0.001), and for infants with versus without neurologic symptoms (20/45 [44]%) versus 49/181 [27.1%]; p=0.02) (**Table 2**).

**Figure 2:**
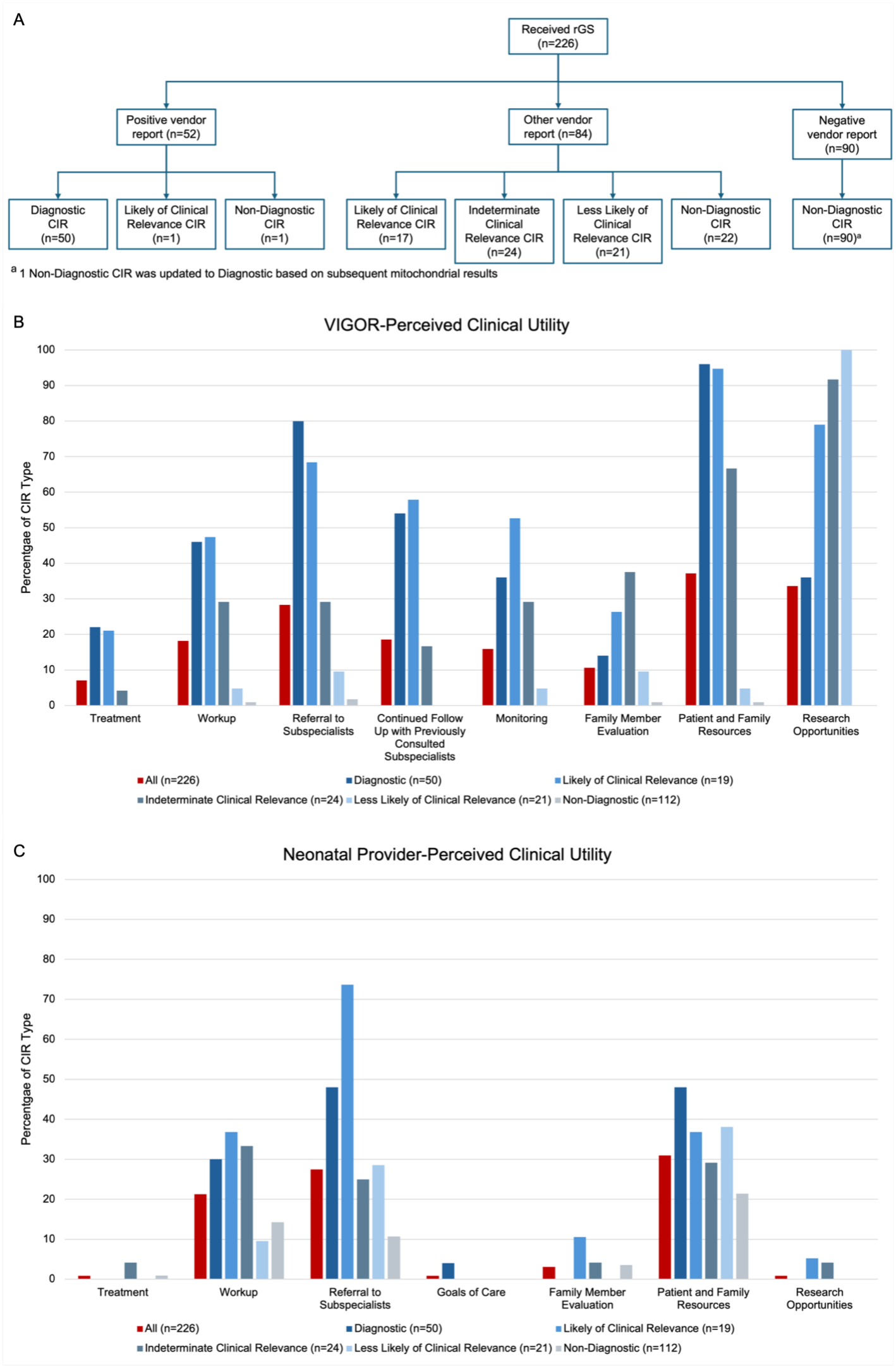
Summary of Rapid GS Results and Clinical Utility. (A) Summary of vendor report types and CIR types. (B) VIGOR-perceived clinical utility based on recommendations made in the CIR. (C) Clinician-perceived clinical utility based on neonatologist post-disclosure surveys. rGS, rapid genomic sequencing; CIR Clinical Interpretive Report.

The 69 infants with diagnostic findings had 82 variants reported relevant to the clinical indication, including 53 pathogenic variants (65%), 19 likely pathogenic variants (23%), and 10 variants of uncertain significance (VUS) considered clinically relevant (12%). 173/226 (76.5%) families opted in to secondary findings, of which 10/173 infants (5.8%) had secondary findings reported. In addition, 8/226 infants (3.5%) had incidental findings.

We evaluated the clinical utility of the rGS results based on the recommendations made in the CIRs (VIGOR-perceived utility; subset previously reported^54^; **Figure 2B**) and the responses of the neonatologists to the post-disclosure surveys (provider-perceived utility; **Figure 2C**). Apart from the vendor report recommendation to discuss results with genetics/genetic counseling, the CIR made clinical management recommendations for 95/226 infants (42.0%), including considerations for treatment (16/226 infants, 7.1%), workup (41/226, 18.1%), referral to subspecialists (64/226, 28.3%), continued follow up with previously consulted subspecialists (42/226, 18.6%), monitoring (36/226, 15.9%), and family member evaluation (24/226, 10.6%). In addition, the CIR provided patient and family resources for 84/226 infants (37.2%) and research opportunities for 76/226 infants (33.6%). Site neonatologists (55 unique) filled out post-disclosure surveys for 193/226 infants (85.4%; for one set of twins who had non-diagnostic results and a joint disclosure, only one disclosure survey was completed). For most infants, neonatologists viewed the CIR prior to disclosure (181/191, 94.8%) and found the CIR very (150/181, 83.3%) or somewhat (29/181, 16.0%) helpful; the perceived usefulness of the CIR did not differ based on the CIR type. Neonatologists reported clinical management changes after the disclosure (including changes based on the information provided in the CIR if viewed) for 89/193 infants (46.1%). These included changes in treatment (2/193, 1.0%), workup (48/193, 24.9%), referrals (62/193, 32.1%), goals of care (2/193, 1.0%), and family member evaluation (7, 3.6%). In addition, neonatologists reported providing patient and family resources to families of 70/193 infants (36.3%) and identifying research opportunities for 2/193 (1.0%).

## Discussion

VIGOR was a proof-of-concept implementation study of a virtual delivery model for genomic care in safety-net NICU settings. We found high and equitable penetration of our model, which delivered rGS in a timely manner with high diagnostic yield and clinical utility for infants with suspected genetic disorders in these settings.

For our primary outcome of penetration, most eligible infants completed the study process from referral through disclosure (71.4%); this did not differ by maternal race/ethnicity, maternal language, or site. We recruited a diverse sample of participants across multiple states, including 60% of infants with non-Hispanic black or Hispanic maternal race/ethnicity, representing populations historically underrepresented in genomic studies.

Parents of 15.6% of eligible infants declined participation, and this likely underestimates refusal because some parents could not be reached by the study team. This rate is lower than that reported in several other NICU rGS studies, including NSIGHT2 (31%), NICUSeq (∼35%), and SeqFirst-neo (40%), and comparable to GEMINI (11%) and Farnaes et al (12.5%).^12, 14, 24, 26, 30^ Although we did not conduct decliner surveys, limited genetic literacy, mistrust, or feeling overwhelmed during the NICU admission may have contributed; understanding these reasons will be important for designing interventions to scale equitable genomic care.^39^

Our turnaround time, diagnostic yield, and clinical utility are comparable to prior NICU rGS studies, acknowledging varied eligibility criteria and outcome definitions.^5–31^ However, many prior rGS studies recruited from US pediatric referral centers, which are likely enriched for infants with genetic disorders who required transfer to such centers rather than from birth hospitals and/or safety-net centers as we did here. Of note, the SouthSeq study similarly targeted recruitment of minoritized populations. Compared to SouthSeq, which performed non-rapid proband-only genome sequencing for a cohort of 74% racial/ethnic minority or medically underserved infants (diagnostic yield 30%), our study performed rapid sequencing, allowing more timely genetic diagnosis, and enrolled biological parents whenever available, helping results interpretation.^6, 39^ Building on prior studies, our study demonstrates that critically ill infants in birth hospital and safety-net settings also carry substantial burden of underlying genetic disorders, and supports rGS implementation in these settings.

Key components of our virtual delivery model provided by the study team at our pediatric referral center included virtual education, remote consent, customized CIR creation, and remote support for site neonatologists throughout the process. These components aimed to address barriers identified in our pre-implementation focus groups with safety-net neonatal providers: limited time, limited genetics expertise, and discomfort interpreting results.^43^ The CIR was a key implementation strategy; most neonatologists found it useful and it was the resource most commonly used to prepare for disclosures.^54, 57^ SouthSeq found that neonatologists made more errors than genetics experts when disclosing results, even after training.^48, 58^ Although we did not measure errors, resources like the CIR may help neonatologists with disclosing results accurately, especially at sites without clinical genetics services. Although neonatologists in our study often preferred having a local genetics expert present at disclosure when available, most reported feeling comfortable disclosing results.^57^ Creating and delivering each CIR promptly required effort from multiple genetics experts on the BCH VIGOR team and may be an area where artificial intelligence can help reduce this burden as the model scales.

Site neonatologists also played key roles in our model, including identifying eligible patients, referring and ordering testing, and disclosing results. Our pre-implementation focus groups revealed that neonatal providers in safety-net settings view rGS as important, are frustrated by their lack of access to it, and value their relationships with families and their ability to provide local family-centered care.^43^ By engaging neonatologists, our model addressed these findings and kept the rGS process centered on neonatologists and families in a familiar local setting. Prior studies have demonstrated that local “champions” can be an important implementation strategy; consistent with this, neonatologists reported being motivated to participate in the rGS process, including leading disclosures, to support families and improve care.^44^ Together with prior studies of telemedicine in clinical genetics, our findings highlight the promise of virtual models for delivering genomic care where the clinical genetics workforce is limited.^44, 59–61^

Strengths of our study include the use of an established implementation science framework, the inclusion of a range of safety-net NICUs across the US, including several without on-site clinical genetics services, a virtual delivery model that allowed infants to receive rGS without transfer or delay, and the integration of neonatologists into the rGS process, which leveraged their existing relationships with families. Limitations include the enrollment of only English- or Spanish-speaking families, which may limit generalizability. As discussed above, we did not perform decliner surveys. As a virtual center, our study team was not at the bedside and relied on clinical information provided by the sites, which may have impacted our interpretation of rGS results and CIR recommendations. However, sequencing laboratories face the same limitation in standard practice, and we attempted to obtain updated clinical information when creating CIRs. In addition, our study team, rather than local neonatologists, obtained consent. Although this centralized consent model was feasible and relieved local neonatologists of the consent burden, the ability of neonatologists to obtain consent for rGS should be explored in future studies. We reported short-term clinician-perceived clinical utility of rGS results; future studies should investigate parent-perceived personal and clinical utility of rGS results and the impact of rGS on longer-term infant and family outcomes. Sustaining rGS at these sites after research funding for testing ends is not guaranteed. We did not assess cost, an important implementation outcome for the future; analyses of other implementation outcomes, including feasibility, acceptability, and sustainability, is ongoing.

## Conclusion

In conclusion, our virtual delivery model for rGS achieved high and equitable penetration, timely results, and high diagnostic yield and clinical utility for infants with suspected genetic disorders in safety-net NICU settings. Our findings suggest that such infants should not need to be transferred to referral centers solely to access rGS and that virtual delivery models can overcome barriers that disproportionately affect genomic care for minoritized and medically underserved populations. These results support broader dissemination of virtual delivery models in NICU settings.

## Data Availability

Deidentified demographic and clinical data is available in the Supplementary Tables. Variants were deposited in ClinVar per the policies of the clinically accredited laboratory that performed genomic sequencing. Deidentified genomic sequencing data is in the process of being deposited in dbGaP and will be available to qualified investigators who receive dbGaP approval to access the data.

## Acknowledgments

We thank the families and neonatal providers who participated in this study.

## VIGOR Network Members

Pankaj Agrawal, Tyler Allcroft, Vineet Bhandari, Catherine Brownstein, Luis Cantu Jr, Ellen Dean, Alissa M D’Gama, Jessica Douglas, Henry A Feldman, Maria Franco Fuenmayor, Madeline French, Casie A Genetti, Jenifer Gehlsen, Dhruv Gupta, Sonia Hills, Dynio Honrubia, Amy Kritzer, Stefan M Leonard, Qifei Li, Melinda Martinez, Susan McIntyre-Major, Margaret Parker, Kaitlyn E Phillips, Samia Binta Rahman, Manimaran Ramani, Lawrence Rhein, Robert Rothstein, Odalys Salinas, Andres Santana, Klaus Schmitz-Abe, Anyssa Serna, Faye Shapiro, Anjana Bhami Shenoy, Lindsey Simoncini, Bharati Sinha, Aubrie Soucy Verran, Anéya Sousa, Marione Tamase Newsam, Meghan Werner, Jessica Whitney, Monica H Wojcik, Vanessa Young, Timothy Yu

## Abbreviations

BCH: Boston Children’s Hospital
CIR: Clinical Interpretive Report
CLIA: Clinical Laboratory Amendment
IQR: interquartile range
IRB: Institutional Review Board
NICU: neonatal intensive care unit
REDCap: Research Electronic Data Capture
rGS: rapid genomic sequencing
VIGOR: VIrtual GenOme CenteR
VUS: variant of uncertain significance

## Contributors Statement Page

Dr. A.M. D’Gama conducted formal analyses, curated and visualized data, drafted the initial manuscript, and critically reviewed and revised the manuscript.

S. Hills recruited participants, collected data, conducted formal analyses, curated and visualized data, and critically reviewed and revised the manuscript.

J. Douglas recruited participants, coordinated and supervised data collection, and critically reviewed and revised the manuscript.

Dr. M.H. Wojcik and C. Genetti collected data and critically reviewed and revised the manuscript.

M. Werner and S.M. Leonard recruited participants, collected data, and critically reviewed and revised the manuscript.

V. Young coordinated and supervised study ethics and critically reviewed and revised the manuscript.

Dr. K. Schmitz-Abe curated data and critically reviewed and revised the manuscript.

Dr. P.B. Agrawal, Dr. T.W. Yu, and Dr. M.G. Parker conceptualized and designed the study, acquired funding, supervised the study, and critically reviewed and revised the manuscript.

All authors approved the final manuscript as submitted and agree to be accountable for all aspects of the work.

