## Supplementary for "Implementation of a virtual delivery model for rapid genomic sequencing in safety-net NICUs"

### Supplementary Methods

**Participating sites:** The participating safety-net NICU sites were Boston Medical Center (Boston, MA), Baystate Medical Center (Springfield, MA), Cooper University Hospital (Camden, NJ), Driscoll Children’s Hospital Rio Grande Valley (Edinburg, TX), University of Texas Medical Branch at Galveston (Galveston, TX), University of Miami/Jackson Health System (Miami, FL), UMass Chan Medical Center (Worcester, MA), The Hospitals of Providence – East and Memorial campuses (El Paso, TX), and The University of South Alabama Children’s and Women’s Hospital (Mobile, AL).

**Logistical criteria for infant eligibility:** We included infants with at least one biological parent available for consent and participation who spoke English or Spanish and at least one parent who intended to care for the infant in the US for 12 months following NICU discharge. We excluded infants if the infant was in or intended to be placed in state custody, if the infant was decreased, transferred, or discharged from the participating NICU prior to enrollment, or if one or more parents objected to the infant’s enrollment.

**Provider education:** Neonatal providers were provided with access to publicly available educational videos created by the study team focused on identification of infants with suspected genetic disorders, genetic testing in the NICU, and interpreting and disclosing results (https://www.virtualgenomecenter.org/education).

**Survey Details:** Enrolled caregivers were sent a survey at enrollment and could receive a $15 gift card for survey completion. Caregiver surveys included questions about caregiver and infant demographic features. Neonatal providers were sent a survey immediately following each disclosure and could receive a $20 gift card per survey completion. Provider surveys included questions about provider preparation for the disclosure, perception of the CIR and disclosure, and next steps in the infant’s clinical care after viewing the CIR and disclosure. Survey reminders were sent weekly for up to four weeks.

**Data Collection Details for Infant Features:** Upon referral, sites provided a free text clinical indication for rGS, which we categorized into one or more of the following: one or more congenital anomalies, dysmorphic features, neurologic symptoms, suspected metabolic disease, growth/feeding issues, other suspected Mendelian condition, family history of a genetic disorder (without known molecular genetic diagnosis in family members). Infant race/ethnicity was collected from caregiver enrollment surveys using National Institutes of Health categories. Participating sites completed medical record abstraction forms for each infant at enrollment and at NICU discharge, which included the infant’s date of birth, sex assigned at birth, gestational age, birth weight, medical course, and date and disposition from NICU admission.

**Data Collection Details for Parent Features:** Maternal race/ethnicity and language were collected from site screening logs that abstracted race/ethnicity and language reported by mothers from medical records. Paternal/other caregiver race/ethnicity was collected from surveys and language was that used for study consent. All caregiver race/ethnicity data was collected using NIH categories. Caregiver age at enrollment was based on date of birth collected from caregiver consent forms. Caregiver household income, place of birth, educational attainment, marital status, and employment status were collected from surveys.

**Supplementary Table 1: Baseline characteristics of enrolled parents of infants who received rGS.[a,b]**

| | **Mothers (N = 221)[c,d]** | **Fathers (N = 174)[e,f]** |
| --- | --- | --- |
| **Race/Ethnicity; N (%)** | | |
| American Indian/Alaskan Native | 0/221 (0) | 1/174 (0.6) |
| Asian | 4/221 (1.8) | 6/174 (3.4) |
| Black/African-American | 39/221 (17.6) | 11/174 (6.3) |
| Hispanic | 82/221 (37.1) | 35/174 (20.1) |
| White | 79/221 (35.7) | 37/174 (21.3) |
| Multiple | 2/221 (0.9) | 4/174 (2.3) |
| Other[g] | 1/221 (0.5) | 3/174 (1.7) |
| Decline to answer | 0/221 (0) | 2/174 (1.1) |
| Unknown | 14/221 (6.3) | 75/174 (43.1) |
| **Language enrolled; N (%)** | | |
| English | 174/221 (78.7) | 139/174 (79.9) |
| Spanish | 47/221 (21.3) | 35/174 (20.1) |
| **Age at enrollment; N (%)** | | |
| <20 years old | 11/221 (5.0) | 4/174 (2.3) |
| 20-29 years old | 80/221 (36.2) | 63/174 (36.2) |
| 30-39 years old | 121/221 (54.8) | 76/174 (43.7) |
| ≥40 years old | 9/221 (4.1) | 31/174 (17.8) |
| **Household Income; N (%)** | | |
| Less than $20,000 | 31/221 (14.0) | 14/174 (8.0) |
| $20,000-$49,999 | 30/221 (13.6) | 14/174 (8.0) |
| $50,000 or more | 53/221 (24.0) | 51/174 (29.3) |
| Decline to answer | 15/221 (6.8) | 12/174 (6.9) |
| Unknown | 92/221 (41.6) | 83/174 (47.7) |
| **Place of Birth; N (%)** | | |
| United States (including territories) | 106/221 (48.0) | 68/174 (39.1) |
| Outside United States | 45/221 (20.4) | 30/174 (17.2) |
| Decline to answer | 1/221 (0.5) | 0/174 (0) |
| Unknown | 69/221 (31.2) | 76/174 (43.7) |
| **Highest Level of Education Completed; N (%)** | | |
| Did not complete high school | 9/221 (4.1) | 6/174 (3.4) |
| High school/GED | 49/221 (22.2) | 31/174 (17.8) |
| Some college/Associate’s | 39/221 (17.6) | 27/174 (15.5) |
| College | 27/221 (12.2) | 17/174 (9.8) |
| Graduate school | 20/221 (9.0) | 15/174 (8.6) |
| Decline to answer | 7/221 (3.2) | 3/174 (1.7) |
| Unknown | 70/221 (31.7) | 75/174 (43.1) |
| **Marital Status; N (%)** | | |
| Married/Living with partner | 114/221 (51.6) | 86/174 (49.4) |
| No current partner | 23/221 (10.4) | 4/174 (2.3) |
| Decline to answer | 12/221 (5.4) | 6/174 (3.4) |
| Other/Unknown | 72/221 (32.6) | 78/174 (44.8) |
| **Employment Status; N (%)** | | |
| Employed full time | 57/221 (25.8) | 70/174 (40.2) |
| Employed part time | 15/221 (6.8) | 9/174 (5.2) |
| Working without pay | 3/221 (1.4) | 0/174 (0) |
| Not employed but looking for work | 35/221 (15.8) | 6/174 (3.4) |
| Not employed and not looking for work | 25/221 (11.3) | 3/174 (1.7) |
| Decline to answer | 15/221 (6.8) | 11/174 (6.3) |
| | **Mothers (N = 221)[c,d]** | **Fathers (N = 174)[e,f]** |

| | | |
| --- | --- | --- |
| Unknown | 71/221 (32.1) | 75/174 (43.1) |

rGS, rapid genomic sequencing; GED, General Educational Development.

[a] Excludes 2 enrolled non-parent caregivers for which only age and language data are available

[b] For 1 enrolled mother and 1 enrolled father of non-twin siblings, data at enrollment of first infant was used

[c] For 2 sets of enrolled twins and 1 set of enrolled non-twin siblings, the enrolled mother of each set was only counted once

[d] Includes 2 enrolled non-biological mothers

[e] For 1 set of enrolled non-twin siblings, the enrolled father was only counted once

[f] Includes 3 enrolled non-biological fathers

[g] Individual racial categories not specified beyond other
